# Evaluating Screening and DoxyPEP Interventions for Syphilis-HIV Co-infection in Men Who Have Sex with Men in Los Angeles County

**DOI:** 10.64898/2026.12.08.26369935

**Authors:** Citina Liang, Ayako Miyashita Ochoa, Alexandra C. Avendaño, Juli Carlos-Henderson, Lydia Lising, Jane Rohde Bowers, Sonali Kulkarni, Kathleen Poortinga, Kwa Sey, Julie Tolentino, Mario J Pérez, Ian W. Holloway, Sze-chuan Suen

## Abstract

**Background:** Syphilis incidence remains high among men who have sex with men (MSM) in the United States, and Los Angeles County (LAC) has the largest MSM population of any U.S. county, making it a priority setting for syphilis control. As doxycycline post-exposure prophylaxis (DoxyPEP) enters sexually transmitted infection (STI) prevention practice, expanding syphilis screening and DoxyPEP is a timely policy question with uncertain health and economic effects. Because syphilis and HIV share transmission networks and care pathways, we evaluated alternative syphilis prevention strategies using an integrated HIV-syphilis modeling framework.

**Methods and Findings:** We used an individual-level dynamic simulation model that captured HIV and syphilis prevention, transmission, disease progression, screening, diagnosis, treatment, and care engagement among MSM in LAC, and was calibrated to local surveillance data. We evaluated outreach screening expansion, DoxyPEP expansion, their combinations, and strategies targeted by care engagement status from 2027 through 2035. Outcomes included cumulative early syphilis cases and HIV infections averted and incremental costs from the health care sector perspective in 2024 US dollars.

Under the status quo, the model projected 20,340 (95% uncertainty interval [UI]: 19,894 to 20,776) early syphilis cases and 9,009 (95% UI: 8,989 to 9,029) HIV infections from 2027 through 2035. Outreach screening of 4,000 to 12,000 additional MSM per month averted 7,093 to 13,951 early syphilis cases and 243 to 474 HIV infections, at incremental costs of $107.1 million to $260.6 million. DoxyPEP expansion (6- to 18-fold increases in initiation probability) averted 5,107 to 11,282 early syphilis cases and 60 to 173 HIV infections, at incremental costs of $37.1 million to $116.0 million ($7,264 to $10,286 per early syphilis case averted). Combined strategies averted the most, up to 16,149 (79%) early syphilis cases, at an incremental cost of $357.8 million. Additional HIV treatment accounted for 43% to 55% of the incremental cost of screening expansion. Targeting interventions to individuals engaged in care yielded the lowest costs per early syphilis case averted among main interventions ($5,396 for 12-fold DoxyPEP expansion and $5,975 for outreach screening of 8,000 MSM per month). However, at equal screening volumes, targeting individuals not engaged in care averted more early syphilis cases (11,731 versus 8,652) and HIV infections (424 versus 62). Main limitations include LAC-specific calibration and uncertainty in future transmission intensity and outreach costs.

**Conclusions:** In this model-based evaluation, expanding syphilis screening and DoxyPEP reduced projected early syphilis cases and HIV infections, but their economic performance differed by prevention objective and target population. DoxyPEP expansion had lower costs per early syphilis case averted than untargeted screening, whereas screening generally had lower costs per HIV infection averted. Combined strategies achieved the greatest reductions at higher costs. These allocation decisions recur across high-burden settings, so the modeling framework and the trade-offs identified here may inform prevention prioritization in other jurisdictions after local recalibration, helping decision-makers act under care delivery and budget constraints.

**Author Summary:** *Why Was This Study Done?:*

- Syphilis and HIV burden remains high among men who have sex with men in the United States, and Los Angeles County has the largest population of men who have sex with men of any US county.
- Syphilis and HIV are linked through overlapping sexual networks and healthcare services, making it important to evaluate the effects of intervention strategies on both infections and their associated healthcare costs.
- Expanded syphilis screening and preventive doxycycline taken after sex may reduce infections, but their comparative health and economic effects remain uncertain.

*What Did the Researchers Do and Find?:*

- We used an individual-level, dynamic transmission simulation model based on local data to compare expanded syphilis and HIV screening, wider use of preventive doxycycline, combinations of the two, and strategies targeting people with different levels of healthcare engagement among men who have sex with men in Los Angeles County from 2027 through 2035.
- Without additional interventions, the model projected approximately 20,300 early syphilis cases and 9,000 HIV infections; expanded screening prevented approximately 7,100 to 14,000 syphilis cases and 240 to 470 HIV infections, while expanded doxycycline use prevented approximately 5,100 to 11,300 syphilis cases and 60 to 170 HIV infections.
- Doxycycline expansion cost less per syphilis case prevented, whereas screening generally cost less per HIV infection prevented; targeting people already engaged in care reduced costs per syphilis case prevented, but screening the same number of people not engaged in care prevented more syphilis cases and HIV infections.

*What Do These Findings Mean?:*

- No single strategy was best for all prevention goals. The choice between screening and DoxyPEP depends on whether the priority is syphilis prevention, HIV prevention, or both, as well as available resources.
- Although targeting people already engaged in care may improve economic efficiency, prioritizing these populations alone risks leaving people with less access to healthcare underserved.
- These projections are specific to Los Angeles County and depend on local epidemic patterns, uncertain future syphilis transmission, and implementation costs; other jurisdictions would need to adapt the model using local data before applying the findings.

## Introduction

Syphilis incidence remains substantially elevated among men who have sex with men (MSM) in the United States, with California and Los Angeles County (LAC) carrying a disproportionate share of the national burden [1–3]. LAC has the largest MSM population of any U.S. county [4,5], so the trajectory of its syphilis epidemic and the control strategies adopted there carry relevance beyond the county. Decisions about how to scale or target additional control strategies, beyond existing prevention and treatment programs, require approaches that are not only epidemiologically effective but also economically sustainable [2].

Early diagnosis and doxycycline post-exposure prophylaxis (DoxyPEP), now entering routine sexually transmitted infection (STI) prevention practice, may reduce transmission and its downstream health consequences, but their relative effectiveness and implementation costs remain uncertain. Screening expansion reduces transmission by reducing the size of the pool of infectious individuals [6,7], whereas DoxyPEP directly reduces acquisition risk after exposure [8]. These strategies differ in mechanism, implementation cost, time to impact, downstream healthcare savings, and scalability. Their effectiveness and implementation costs may also interact through care engagement status. Individuals already engaged in one or more care services may be more reachable for additional services and may face different marginal costs and benefits of expansion. The comparative value of alternative, combined, and targeted strategies therefore requires formal evaluation.

Evaluating these strategies also requires accounting for the close interplay between the HIV and syphilis epidemics among MSM. The two infections spread through overlapping sexual networks, share behavioral and structural risk factors, and are often managed through interconnected prevention and care pathways [9]. Reflecting these shared risks, HIV and syphilis testing are commonly delivered together, and individuals on HIV pre-exposure prophylaxis (PrEP) or antiretroviral therapy (ART) often undergo more frequent syphilis screening through ongoing clinical contact [6]. In addition, syphilis progression, recurrence, and treatment effectiveness may differ for people with HIV (PWH) [10]. Accordingly, a policy-relevant framework should jointly represent transmission, disease progression, care engagement, and prevention uptake across both infections.

In this study, we developed and applied an individual-level dynamic simulation model that jointly represents HIV and syphilis among MSM in LAC. Building on a previously published HIV microsimulation framework [11], we incorporated syphilis natural history and intervention pathways and calibrated the model to local surveillance data. We evaluated syphilis screening expansion through outreach programs, increased DoxyPEP uptake, their combinations, and approaches targeted by care engagement status. For each strategy, we estimated epidemiologic and economic outcomes, including early syphilis cases and HIV infections averted, health care costs, and incremental cost per case averted, and assessed robustness under alternative future transmission assumptions, reduced DoxyPEP and syphilis treatment effectiveness, and alternative unit costs. These analyses inform local syphilis and HIV control decisions in LAC by identifying which strategies avert the most cases under alternative scale-up and targeting approaches, and identifying major cost components. Although calibrated to LAC, the framework and trade-offs it reveals are intended to transfer to other high-burden jurisdictions after local recalibration.

## Methods

### Model Overview

We developed an individual-level dynamic simulation model to represent HIV and syphilis transmission, disease progression, prevention, and care among MSM in LAC and to evaluate the epidemiologic and economic consequences of alternative syphilis control strategies.

The model follows individuals over time and tracks person-level sociodemographic characteristics, including age, race/ethnicity, housing status, and methamphetamine use, as well as clinical and care-related attributes, including HIV and syphilis infection, diagnosis and treatment status, HIV PrEP and DoxyPEP uptake status, and, when relevant, time since syphilis infection and recovery. These characteristics influence sexual behavior and infection risk and are used to update each individual’s care engagement status. For both infections, individual infection risk is updated at each time step based on infectious prevalence by age and race/ethnicity, partner numbers, assortative mixing, and prevention and care status (see *Transmission Dynamics* and Appendix Section 2.1).

The model integrates two interacting components (Fig 1; panel A, syphilis; panel B, HIV). The HIV component represents HIV acquisition, stage progression, diagnosis, ART status, and PrEP use, following the structure of the previously published HIV model [11] (Appendix Section 2.3). The syphilis component includes three health states: susceptible, early syphilis, and late latent syphilis. Early syphilis, comprising primary, secondary, and early latent infection, was modeled as transmissible, whereas late latent syphilis was modeled as non-transmissible, consistent with sexual infectiousness being concentrated in the first year of infection [6,12]. This structure captures intervention-relevant differences in diagnosis, treatment, and progression across syphilis stages. More complex manifestations, including neurosyphilis, ocular syphilis, or otosyphilis, were not modeled separately because they involve distinct clinical pathways outside the scope of this policy analysis. HIV-syphilis interactions are incorporated within this integrated framework and described below.

**Fig 1.**
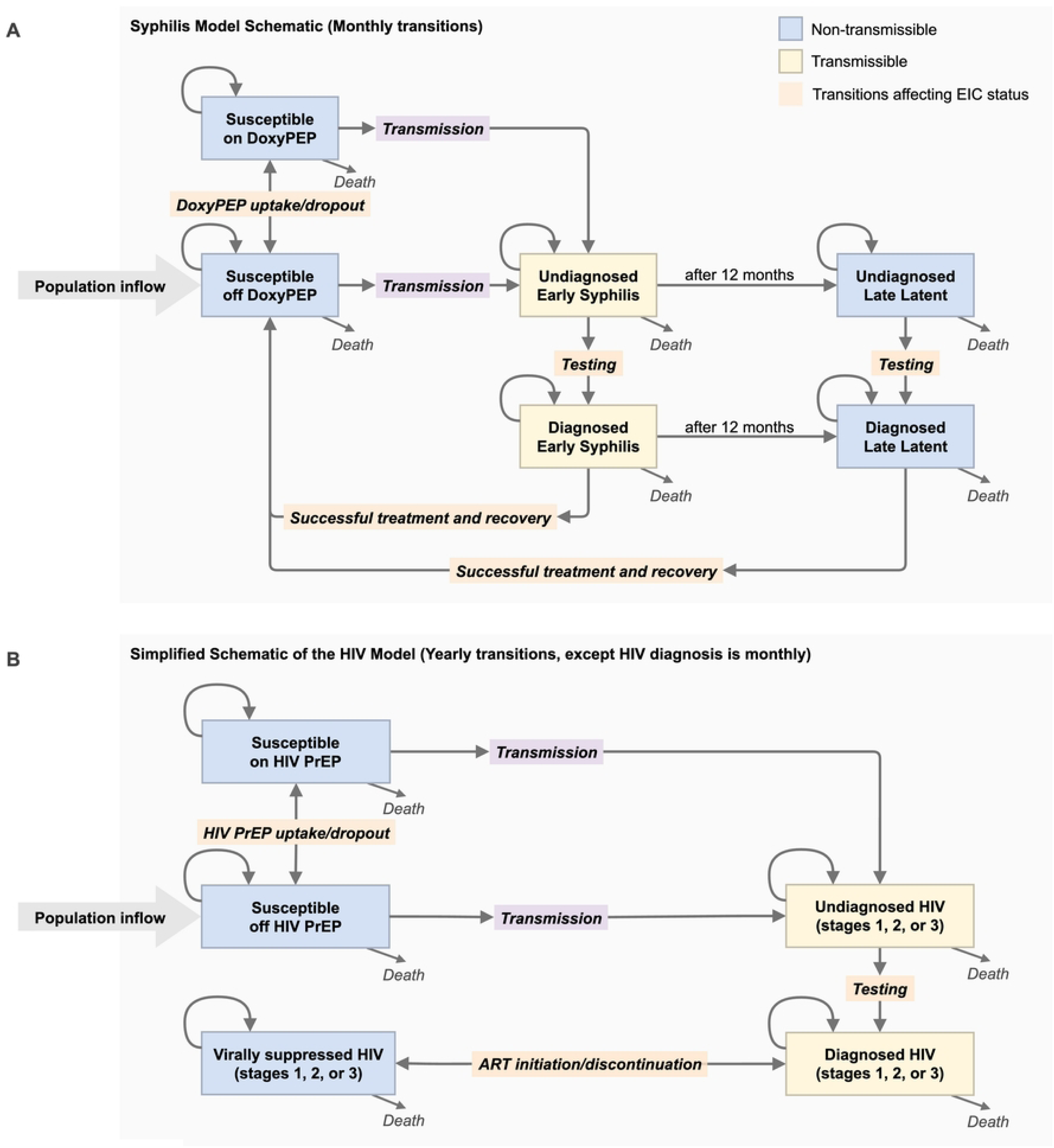
Integrated HIV and syphilis state-transition schematic of the microsimulation. **(A) Syphilis component (monthly transitions).** Individuals are classified as susceptible (with or without DoxyPEP use), undiagnosed or diagnosed early syphilis (comprising primary, secondary, and early latent syphilis), or undiagnosed or diagnosed late latent syphilis. Early syphilis is modeled as transmissible (yellow); susceptible and late latent states are non-transmissible (blue). Untreated or unsuccessfully treated early syphilis progresses to late latent syphilis after 12 months. Successful treatment returns individuals to the susceptible state (we assumed no protective immunity after treatment), and individuals who recover are classified as EIC in the month of recovery and the following 12 months. **(B) HIV component (yearly transitions, except HIV diagnosis at syphilis tests, which is monthly).** Individuals are classified as susceptible (with or without HIV PrEP use), undiagnosed HIV, diagnosed HIV, or virally suppressed HIV. For visual clarity, CDC-defined HIV stages 1, 2, and 3 are not depicted as separate compartments in the schematic but are included in the model. Untreated, non-virally suppressed HIV is modeled as transmissible (yellow); susceptible and virally suppressed states are non-transmissible (blue). **(A and B)** Self-loops indicate that individuals may remain in the same state from one time step to the next. New susceptible individuals enter the population each month and join the modeled age groups at age 15, and natural and HIV-related mortality is implemented within the annual HIV cycle; both act on individuals in both components. Orange labels indicate transitions that update EIC status. **Abbreviations:** ART, antiretroviral therapy; CDC, Centers for Disease Control and Prevention; DoxyPEP, doxycycline post-exposure prophylaxis; EIC, engaged in care; HIV, human immunodeficiency virus; PrEP, pre-exposure prophylaxis.

Susceptible individuals could acquire infection and transition to early syphilis; untreated or unsuccessfully treated early syphilis progressed to late latent after 12 months. Individuals in either stage could be diagnosed through routine screening, with screening intervals determined by care engagement status, or through testing at DoxyPEP or PrEP initiation. Early syphilis could additionally be diagnosed through symptom-driven care seeking, a pathway not modeled for late latent syphilis because symptoms are generally minimal or absent [6]. For late latent syphilis, the probability of screening was also assumed to decline with time since infection (Table 1; Appendix Section 3.1). Diagnosed individuals were offered stage-appropriate treatment, which they completed with a probability that varied by stage and housing status (Table 1; Appendix Section 3.2). Successful treatment returned individuals to the susceptible state without assumed immunity to reinfection, whereas incomplete or unsuccessful treatment left individuals infected and eligible for subsequent treatment attempts.

**Table 1.** Key model inputs and calibrated parameters for the microsimulation.

| **Model input or parameter** | **Value** | **Source** |
|---|---|---|
| **Initial population, December 2012** |  |  |
| MSM population in Los Angeles County | 251,521 | [11] |
| MSM with HIV | 46,028 | [11] |
| MSM with early syphilis<sup>a</sup> | 1,212 | Calibrated (undiagnosed) and [3,15] (diagnosed) |
| MSM with late latent syphilis | 1,187 | Estimated (undiagnosed) and [3,15] (diagnosed) |
| MSM with undiagnosed early syphilis | 1,042 | Calibrated |
| **Syphilis transmission intensity** |  |  |
| Syphilis transmission intensity, 2013–2018 | 0.091 | Calibrated |
| Syphilis transmission intensity, 2019–2026 | 0.088 | Calibrated |
| Syphilis transmission intensity, 2027–2035, base case | 0.097 | Assumption |
| Syphilis transmission intensity, 2027–2035, sensitivity scenario 1 | 0.088 | Assumption |
| Syphilis transmission intensity, 2027–2035, sensitivity scenario 2 | 0.095 | Assumption |
| Syphilis transmission intensity, 2027–2035, sensitivity scenario 3 | 0.100 | Assumption |
| **Relative-risk modifiers for acquisition** |  |  |
| Syphilis acquisition relative risk by age group<sup>b</sup> (reference: MSM age 15–24) | [1, 1.61, 1.22, 0.59] | Calibrated (starting values from [16]) |
| Syphilis acquisition relative risk by race/ethnicity<sup>c</sup> (reference: White MSM) | [1.25, 1.07, 1] | Calibrated |
| Syphilis acquisition relative risk for people with HIV (reference: HIV-negative MSM) | 3.00 | Calibrated |
| Syphilis acquisition relative risk for people experiencing homelessness (PEH) (reference: housed MSM) | 6.48 | Calibrated |
| Syphilis acquisition relative risk for individuals engaged in care (EIC) (reference: individuals not engaged in care [not-EIC]) | 1.41 | [17] |
| HIV acquisition relative risk for people with syphilis (reference: syphilis-negative MSM) | 3.21 | [18] |
| HIV acquisition relative risk associated with methamphetamine use | 1.50 | [19] |
| HIV transmission multiplier (applied to the transmission constant of the HIV model) | 0.779 | Calibrated |
| **Model input or parameter** | **Value** | **Source** |
| **DoxyPEP effect and uptake parameters** |  |  |
| Syphilis acquisition reduction with DoxyPEP among MSM using HIV PrEP | 87% | [8] |
| Syphilis acquisition reduction with DoxyPEP among MSM with HIV and HIV-negative MSM not using PrEP | 77% | [8] |
| Monthly DoxyPEP initiation probability among MSM using HIV PrEP, 2023 | 0.00042 (0.5% per year) | Assumption |
| Monthly DoxyPEP initiation probability among MSM not using HIV PrEP, 2023 | 0.00017 (0.2% per year) | Assumption |
| Monthly DoxyPEP initiation probability among MSM using HIV PrEP, 2024 and later | 0.00084 (1.0% per year) | <sup>d</sup> |
| Monthly DoxyPEP initiation probability among MSM not using HIV PrEP, 2024 and later | 0.00033 (0.4% per year) | <sup>d</sup> |
| Monthly DoxyPEP discontinuation probability among MSM using HIV PrEP | 0.0041 | [20] |
| Monthly DoxyPEP discontinuation probability among MSM not using HIV PrEP | 0.0486 | <sup>d</sup> |
| **Syphilis diagnosis parameters** |  |  |
| Monthly routine screening probability, EIC | 0.199 | Calculated by assuming screening every 4.5 months, the midpoint of the 3–6-month interval recommended by [6] |
| Monthly routine screening probability, not-EIC | 0.080 | Calculated by assuming screening every 12 months as recommended by [6] |
| Relative probability of routine screening and of symptom-driven diagnosis for PEH (reference: housed MSM) | 0.5 | Assumption |
| Relative routine screening probability for MSM with undiagnosed HIV (reference: other MSM of the same care-engagement status) | 0.276 | Calibrated |
| Probability of symptom-driven diagnosis of early syphilis still undiagnosed 3 months after infection | 0.25 | [21,22] |
| Late latent syphilis screening probability decay rate (*k* in *p*exp( −*kt*), where *p* is the monthly routine screening probability and *t* is years since infection) | 0.246 | Calibrated |
| **Syphilis treatment parameters** |  |  |
| Probability of completing treatment each time it is offered, early syphilis, PEH | 0.923 | <sup>e</sup> |
| Probability of completing treatment each time it is offered, early syphilis, housed MSM | 0.969 | <sup>e</sup> |
| Probability of completing treatment each time it is offered, late latent syphilis, PEH | 0.456 | <sup>e</sup> |
| Probability of completing treatment each time it is offered, late latent syphilis, housed MSM | 0.547 | <sup>e</sup> |
| Syphilis recovery probability after treatment completion, MSM with HIV | 0.76 | Calculated based on [23,24] |
| **Model input or parameter** | **Value** | **Source** |
| Syphilis recovery probability after treatment completion, HIV-negative MSM | 0.95 | [24] |

<sup>a</sup>Early syphilis includes primary, secondary, and early latent syphilis.
<sup>b</sup>Age groups: 15 to 24, 25 to 34, 35 to 44, and 45 years or older.
<sup>c</sup>Race/ethnicity groups: Black, Hispanic, and White.
<sup>d</sup>Assumption after conversation with Los Angeles County Department of Public Health clinicians and public health practitioners.
<sup>e</sup>Surveillance data provided by Los Angeles County Department of Public Health.
**Abbreviations:** DoxyPEP, doxycycline post-exposure prophylaxis; HIV, human immunodeficiency virus; MSM, men who have sex with men; PEH, people experiencing homelessness; PrEP, pre-exposure prophylaxis.

DoxyPEP use was modeled beginning in April 2023 to reflect the implementation timeline of contemporary clinical guidance [13,14]. Eligibility was reassessed monthly and was restricted to individuals aged 18 years or older without known active syphilis infection [13,14]. We assumed syphilis and HIV testing at DoxyPEP initiation. Individuals who tested negative for syphilis could initiate DoxyPEP, whereas those testing positive were referred for treatment. Among DoxyPEP users, syphilis acquisition risk was reduced by 87% among those using HIV PrEP and by 77% among others, the estimates reported for the trial’s HIV PrEP cohort and cohort of people with HIV, respectively [8]; HIV-negative MSM not using PrEP, who were not enrolled in the trial, were assigned the lower estimate (Table 1).

The initial simulated population, representing December 2012, was based on a previously published HIV microsimulation [11] and supplemented with 2013 surveillance data for MSM in LAC to represent the starting distribution of syphilis-related characteristics. Additional details on population initialization are provided in Appendix Section 1.2.

The full simulation spans 2013 to 2035, with 2013 to 2023 used as the calibration period, 2024 to 2026 as a post-calibration projection period, and 2027 to 2035 as the policy analysis period under alternative epidemic assumptions and intervention scenarios. All intervention scenarios were compared against a status quo scenario reflecting current LAC practice. See Appendix Section 1.1 and Fig S1 for the simulation timeline.

The model was implemented in MATLAB R2024a and run for 300 iterations per scenario, using the same random seeds across scenarios to enable paired comparisons. We report 95% uncertainty intervals (UIs) for mean outcomes and differences between scenarios, constructed from 2,000 bootstrap resamples of paired iterations. These intervals quantify Monte Carlo uncertainty and do not include parameter or structural uncertainty. Cases averted were calculated as differences in cumulative cases between each intervention and the status quo. Additional computational details are provided in Appendix Section 1.5. The model code is available at https://github.com/citina/syphilis-hiv-lac-plosmed.

### HIV and Syphilis Interactions

The model uses a monthly update cycle for syphilis-related processes, including the HIV test done at every syphilis test, and an annual update cycle for other HIV-related processes, to reflect the distinct natural histories of the two infections [6,12]. This multi-timescale structure allows the model to capture the faster progression and intervention dynamics of syphilis while preserving the longer-term course of HIV.

The model captured both biological and care-related interactions between HIV and syphilis. Biologically, each infection elevated the risk of acquiring the other [9], and the probability of recovery following syphilis treatment was lower among PWH than among HIV-negative individuals [10]. Care-related interactions mirrored LAC’s integrated HIV and syphilis services. Consistent with local co-testing guidance [6], routine screening included testing for both HIV and syphilis, enabling the detection of either infection. Consequently, strategies expanding syphilis screening could also lead to earlier HIV diagnosis and treatment. Individuals on HIV PrEP were also more likely to initiate and continue DoxyPEP, and DoxyPEP was assumed to confer greater protection against syphilis acquisition when used concurrently with PrEP (Table 1).

### Transmission Dynamics

Transmission of HIV and syphilis was simulated through sexual contact among MSM in LAC. At each time step, sexual partnerships across age and race/ethnicity strata were modeled using an assortative mixing matrix [25], which specified the probability of partnering with individuals from each stratum, with greater likelihood of within-stratum partnerships. Individual exposure risk depended on the number of partners in each demographic stratum, prevalence of HIV and syphilis within those strata, and individual-level risk modifiers associated with HIV status, syphilis status, and sociodemographic and behavioral characteristics specified in Table 1. Individuals using HIV PrEP were less likely to acquire HIV, with protection varying by adherence. Similarly, individuals using DoxyPEP were less likely to acquire syphilis, with efficacy varying by HIV PrEP status (Table 1; transmission equations in Appendix Section 2.1).

The model incorporated time-varying baseline syphilis transmission intensity. Higher transmission intensity was applied during 2013 to 2018 to reflect increasing reported syphilis incidence [3], and a lower calibrated level was applied from 2019 to 2026 to reproduce the stable and declining incidence observed from 2019 to 2023. See Appendix Section 2.2 and Fig S1 for the transmission intensity timeline.

### Care Engagement Classification

To represent heterogeneity in healthcare access and intervention reach, the model classified each individual monthly as engaged in care (EIC) or not engaged in care (not-EIC). Individuals were classified as EIC if they met at least one of the following conditions: current ART use, HIV PrEP use, DoxyPEP use, or syphilis recovery within the preceding 12 months. However, individuals with HIV who were not receiving ART, including those with undiagnosed HIV, were classified as not-EIC regardless of whether they met other criteria, reflecting that 92% of individuals with diagnosed HIV who receive medical care are prescribed ART, both nationally and among MSM in LAC [26,27]. Individuals newly diagnosed with syphilis or HIV were also classified as EIC for the remainder of the month of diagnosis. Transitions that update EIC status are shown with orange labels in Fig 1. Additional implementation details are provided in Appendix Section 1.3.

Care engagement status was used to stratify routine screening schedules, syphilis acquisition risk, intervention targeting, and clinic visit and outreach costs. EIC individuals were assumed to have more regular contact with the healthcare system and therefore more frequent routine screening and lower incremental outreach costs [28]. In targeted intervention scenarios, additional outreach screens or DoxyPEP initiation visits were directed exclusively to either EIC or not-EIC individuals, in the same number as in the corresponding untargeted strategy (or, in an additional analysis of 4k Screening, with the same program spending), to compare the epidemiologic and economic impacts of reaching different populations.

### Model Parameterization

Model parameters were derived from published literature, LAC HIV/STI surveillance reports, public health program data, and input from local clinicians and public health practitioners (Table 1; Appendix Section 3.3, Table S1). Where evidence permitted, transition probabilities and risk modifiers were stratified by age, race/ethnicity, HIV status, and syphilis status. Two additional dimensions were applied selectively. Housing status further stratified syphilis acquisition risk, syphilis diagnosis and treatment completion, HIV PrEP initiation and continuation, and natural mortality, reflecting reduced healthcare access and difficulty maintaining prescription continuity among individuals experiencing homelessness [29–31] (Appendix Section 1.4).

Methamphetamine use further stratified HIV acquisition risk [19] and natural mortality [32]. Parameters without direct empirical estimates were estimated through model calibration.

### Ethics statement

This study is a mathematical modeling analysis that used only aggregate, de-identified public health surveillance data provided by the LAC Department of Public Health and parameters drawn from previously published, publicly available sources. It did not involve human participants, biological specimens, interaction with individuals, or access to identifiable private information. As such, it did not constitute human subjects research and did not require institutional review board approval or informed consent. Patients and community members were not involved in the design, conduct, or reporting of this study.

### Costs

The economic analysis was conducted from the health care sector perspective, accounting for the full costs of medical services and intervention delivery and outreach, regardless of payer, from 2027 through 2035. We estimated financial costs, that is, the prices of the resources used, with unit costs based on Medi-Cal fee schedule rates [33], published ART drug costs [34,35], and assumed outreach costs. Costs were reported in 2024 U.S. dollars, with prices from other years adjusted using the Consumer Price Index for All Urban Consumers [36]. Patient time, productivity losses, and quality-of-life effects were not counted. Health outcomes were not discounted to maintain interpretability for cases averted, and cost outcomes were not discounted to maintain consistency (Appendix Section 4.1). Reporting follows the CHEERS 2022 checklist (S1 CHEERS Checklist).

DoxyPEP program costs included per-person initiation costs, estimated separately for EIC and not-EIC individuals, and monthly continuation costs; incremental outreach costs were applied to DoxyPEP initiations above the status quo. Syphilis-related costs included screening (a clinic visit and a syphilis test, regardless of the result), symptom-driven visits, outreach costs per person screened through the screening expansion intervention, and stage-specific treatment costs per completed treatment. HIV-related costs included annual PrEP medication and ART costs and one confirmatory test per new HIV diagnosis. Additional HIV testing costs associated with routine and outreach screening, DoxyPEP initiation, and syphilis symptom-driven visits were included in the corresponding visit costs (Table 2 and Appendix Table S2).

**Table 2.** Unit costs used in the economic analysis, 2024 US dollars.

| **Cost item** | **Cost, 2024 US\$** | **Source** |
|---|---|---|
| **DoxyPEP program costs** |  |  |
| DoxyPEP initiation, individuals not engaged in care (not-EIC) (new-patient clinic visit, \$69.30; syphilis, gonorrhea, and chlamydia tests, \$54.86; HIV test, \$20.26; and one month of doxycycline, \$4.20) | \$148.62 | <sup>a,b</sup> |
| DoxyPEP initiation, individuals engaged in care (EIC) (established-patient clinic visit, \$51.66; syphilis, gonorrhea, and chlamydia tests, \$54.86; HIV test, \$20.26; and one month of doxycycline, \$4.20) | \$130.98 | <sup>a,b</sup> |
| DoxyPEP initiation visit with a positive syphilis test, individuals not-EIC (no doxycycline cost) | \$144.42 | <sup>a,b</sup> |
| **Cost item** | **Cost, 2024 US\$** | **Source** |
| DoxyPEP initiation visit with a positive syphilis test, individuals EIC (no doxycycline cost) | \$126.78 | <sup>a,b</sup> |
| DoxyPEP ongoing care, per user-month | \$32.57 | <sup>a,b</sup> |
| Outreach cost per additional DoxyPEP initiation above status quo, individuals not-EIC | \$50.00 | Assumption |
| Outreach cost per additional DoxyPEP initiation above status quo, individuals EIC | \$15.00 | Assumption |
| **Syphilis-related costs** |  |  |
| Syphilis screening or symptom-driven visit, individuals not-EIC (new-patient office visit and rapid plasma reagin test) | \$73.21 | <sup>b</sup> |
| Syphilis screening or symptom-driven visit, individuals EIC (established-patient office visit and rapid plasma reagin test) | \$55.57 | <sup>b</sup> |
| Outreach cost per person screened by an outreach screening program, individuals not-EIC | \$50.00 | Assumption<sup>c</sup> |
| Outreach cost per person screened by an outreach screening program, individuals EIC | \$15.00 | Assumption<sup>c</sup> |
| Early syphilis treatment, per completed treatment (benzathine penicillin G, single dose, and clinic visit) | \$631.40 | b; [6] |
| Late latent syphilis treatment, per completed treatment (3 doses of benzathine penicillin G and 3 clinic visits) | \$1,894.20 | b; [6,37] |
| **HIV-related costs** |  |  |
| PrEP, per person-year | \$12,046.73 | [33,38] |
| ART, per person-year on treatment | \$15,866.88 | [33–35] |
| HIV antigen and antibody test | \$20.26 | [33] |
| HIV confirmatory test, per new HIV diagnosis | \$17.20 | [33] |

<sup>a</sup>Los Angeles County Department of Public Health PrEP program data.
<sup>b</sup>Medi-Cal fee schedule, December 2024 [33]: office visit (CPT 99202, new patient; CPT 99212, established patient), rapid plasma reagin test (CPT 86593), HIV antigen and antibody test (CPT 87389), and benzathine penicillin G (HCPCS J0561: \$28.43 per 100,000 units, including a \$4.46 injection fee that is paid once per injection, so a 2.4-million-unit dose, which is 24 billing units of 100,000 units each, costs \$579.74).
<sup>c</sup>Same per-person outreach costs as for DoxyPEP initiation, applied to every person screened by the program, regardless of the test result (Appendix Section 4.2).
**Note:** All costs are reported in 2024 US dollars.
**Abbreviations:** ART, antiretroviral therapy; CPT, Current Procedural Terminology; DoxyPEP, doxycycline post-exposure prophylaxis; EIC, engaged in care; HCPCS, Healthcare Common Procedure Coding System; HIV, human immunodeficiency virus; not-EIC, not engaged in care; PrEP, pre-exposure prophylaxis.

Total costs were calculated by summing all DoxyPEP, syphilis-related, and HIV costs. Scenario comparisons used incremental costs relative to a status quo scenario reflecting current LAC practice. The framework assumes constant marginal unit costs and does not account for economies or diseconomies of scale, capacity constraints, or non-linear pricing.

### Calibration and Validation

The model was calibrated to annual data for MSM in LAC from 2013 through 2023. Fourteen parameters were fitted in six sequential stages using sequential Latin hypercube sampling, followed by a joint calibration stage involving all parameters. The ten calibration targets included annual early and late latent syphilis diagnoses, new HIV diagnoses, estimated new HIV infections, PrEP use, and the proportion of MSM with HIV who were diagnosed, as well as the distribution of early syphilis diagnoses by HIV status, housing status, age, and race/ethnicity. The best-fitting parameter set was selected by minimizing the weighted mean of target-specific errors averaged across years. Further details of the calibration process, parameters, and targets are provided in Appendix Section 5, Tables S3A–S3B, and Fig S2.

Model fit was assessed against all calibration targets and additional validation outcomes, including late latent syphilis diagnoses by HIV status, housing status, age, and race/ethnicity; HIV diagnoses by race/ethnicity; the number of people living with diagnosed HIV; and PrEP use by age (Appendix Section 7, Table S3B, and Figs S6–S17).

### Intervention Scenarios

We evaluated intervention scenarios beginning in 2027 that expanded syphilis screening, increased DoxyPEP initiation, combined both strategies, or targeted expansion to EIC or not-EIC individuals (Table 3).

**Table 3.** Intervention scenarios evaluated in the model from 2027 to 2035.

| **Scenario** | **Description** |
|---|---|
| Status Quo | Baseline model with no intervention; reflects current syphilis screening and DoxyPEP practices. |
| **Screening expansion** |  |
| 4k Screening | 4,000 additional outreach screenings per month (48,000 annually), randomly allocated to MSM without a current syphilis diagnosis. |
| 8k Screening | 8,000 additional outreach screenings per month (96,000 annually), using the same selection criteria as 4k Screening. |
| 12k Screening | 12,000 additional outreach screenings per month (144,000 annually), using the same selection criteria as 4k Screening. |
| **DoxyPEP**<sup>a</sup> **expansion** |  |
| 6x DP | 6-fold increase in DoxyPEP initiation probability among all eligible MSM. |
| 12x DP | 12-fold increase in DoxyPEP initiation probability among all eligible MSM. |
| 18x DP | 18-fold increase in DoxyPEP initiation probability among all eligible MSM. |
| **Combined strategies** |  |
| 4k Screening + 6x DP | 4,000 additional outreach screenings per month and a 6-fold increase in DoxyPEP initiation probability. |
| 4k Screening + 12x DP | 4,000 additional outreach screenings per month and a 12-fold increase in DoxyPEP initiation probability. |
| 4k Screening + 18x DP | 4,000 additional outreach screenings per month and an 18-fold increase in DoxyPEP initiation probability. |
| 8k Screening + 6x DP | 8,000 additional outreach screenings per month and a 6-fold increase in DoxyPEP initiation probability. |
| 8k Screening + 12x DP | 8,000 additional outreach screenings per month and a 12-fold increase in DoxyPEP initiation probability. |
| 8k Screening + 18x DP | 8,000 additional outreach screenings per month and an 18-fold increase in DoxyPEP initiation probability. |
| 12k Screening + 6x DP | 12,000 additional outreach screenings per month and a 6-fold increase in DoxyPEP initiation probability. |
| 12k Screening + 12x DP | 12,000 additional outreach screenings per month and a 12-fold increase in DoxyPEP initiation probability. |
| 12k Screening + 18x DP | 12,000 additional outreach screenings per month and an 18-fold increase in DoxyPEP initiation probability. |
| **Targeted strategies by care engagement status** |  |
| 8k Screening, EIC | 8,000 additional outreach screenings per month, randomly allocated to EIC individuals without a current syphilis diagnosis. |
| 8k Screening, not-EIC | 8,000 additional outreach screenings per month, randomly allocated to not-EIC individuals without a current syphilis diagnosis. |
| 12x DP, EIC | Additional DoxyPEP initiation visits randomly allocated to eligible EIC individuals, with the monthly number of visits matched to the untargeted 12x DP scenario. |
| 12x DP, not-EIC | Additional DoxyPEP initiation visits randomly allocated to eligible not-EIC individuals, with the monthly number of visits matched to the untargeted 12x DP scenario. |

<sup>a</sup>DoxyPEP initiation was restricted to MSM aged 18 years or older without known active syphilis infection.
**Abbreviations:** DoxyPEP, doxycycline post-exposure prophylaxis; DP, DoxyPEP expansion; EIC, engaged in care; MSM, men who have sex with men; not-EIC, not engaged in care.

Screening expansion scenarios provided outreach screening to an additional 4,000, 8,000, or 12,000 individuals per month from January 2027 through December 2035. Each month, individuals without a current syphilis diagnosis were randomly selected for screening, regardless of infection status. Screening identified individuals with undiagnosed early or late latent syphilis, while those without diagnosed HIV also received an HIV test. For context, the status quo scenario projected approximately 327,000 routine screenings in 2027 (128,000 among EIC and 199,000 among not-EIC individuals), so the 4k, 8k, and 12k Screening programs represented approximately 15%, 29%, and 44% of the baseline annual screening volume.

DoxyPEP expansion scenarios increased initiation probabilities among eligible individuals by 6-, 12-, or 18-fold relative to current practice. Under the 12x DP scenario, the projected number of DoxyPEP users by 2035 was approximately comparable to the projected number of PrEP users in the model, reaching 107% of projected PrEP users (57% under 6x DP and 151% under 18x DP; Appendix Table S5). See Appendix Section 6.1, Figs S3–S5, and Tables S4–S5 for additional details on scenario choices.

Combined strategies expanded both outreach screening and DoxyPEP initiation. Targeted strategies restricted additional outreach screening or additional DoxyPEP initiations to either EIC or not-EIC individuals. In an additional analysis, we compared screening targeted to EIC and not-EIC individuals under equal program budgets (spending on outreach, clinic visits, and syphilis tests), using the budget of untargeted 4k Screening as the reference (Appendix Table S6).

Additional analyses examined a wider range of intervention levels (1,000, 2,000, and 16,000 additional screenings per month and 2- to 20-fold DoxyPEP expansion), as well as targeted strategies across all screening and DoxyPEP expansion levels considered in the main analyses (Appendix Section 6.2, Table S6). Further details of scenario design and the rationale for the selected intervention levels are provided in Appendix Section 6, Figs S3–S5, and Tables S4–S6.

### Sensitivity Analyses

#### Transmission

In the base case, syphilis transmission intensity during the intervention period (2027–2035) was set to 0.097, 6% above the value calibrated for 2013–2018 (0.091). To assess robustness across different epidemic trajectories, we repeated the main intervention comparisons at transmission intensities of 0.088, 0.095, and 0.100 (4% and 10% above the value calibrated for 2013–2018), representing trajectories toward elimination, lower syphilis incidence, and a substantially larger epidemic, respectively (Appendix Fig S1).

#### DoxyPEP and syphilis treatment effectiveness

To explore the potential consequences of reduced DoxyPEP and syphilis treatment efficacy, including those that could arise from lower real-world adherence to DoxyPEP or from antimicrobial resistance (AMR), we conducted three exploratory sensitivity analyses involving the status quo and DoxyPEP expansion strategies (6x, 12x, and 18x DP). In the first two analyses, the protective effect of DoxyPEP against syphilis acquisition was reduced to 80% and 50% of its base-case value, respectively, in both the status quo and expansion strategies. In the third analysis, we retained the 50% DoxyPEP efficacy reduction and additionally reduced the probability of recovery following syphilis treatment by 10% in the expansion strategies only, while keeping treatment efficacy unchanged under the status quo (Appendix Section 6.2, Table S6).

#### Costs

To assess the sensitivity of economic results to cost assumptions, we varied the annual costs of PrEP and ART, two major components of total costs, as well as outreach costs, which were based on assumptions. PrEP costs were evaluated using brand-name ($25,660.80 per person-year) or generic ($166.29 per person-year) prices [33], and ART costs at $27,557.87 or $47,998.55 per person-year (compared with $15,866.88 in the base case), with antiretroviral drugs at the list prices of the least expensive recommended initial regimen (dolutegravir with generic tenofovir disoproxil fumarate and emtricitabine) and of the regimen containing bictegravir, emtricitabine, and tenofovir alafenamide, respectively [39]. Outreach costs were varied to 0.5, 2, 5, and 10 times their base-case values. Each analysis recalculated intervention and status quo costs from the same simulation iterations (Appendix Section 4.3, Table S6).

## Results

### Epidemiologic Impact

Under the status quo, the model projected 20,340 cumulative incident early syphilis cases among MSM in LAC from 2027 through 2035 (95% uncertainty interval [UI]: 19,894–20,776) and 9,009 new HIV infections (95% UI: 8,989–9,029) (Fig 2). Annual incidence of both infections declined overall during this period, although early syphilis incidence initially increased through 2029 before declining (Appendix Section 8.1, Fig S18).

**Fig 2.**
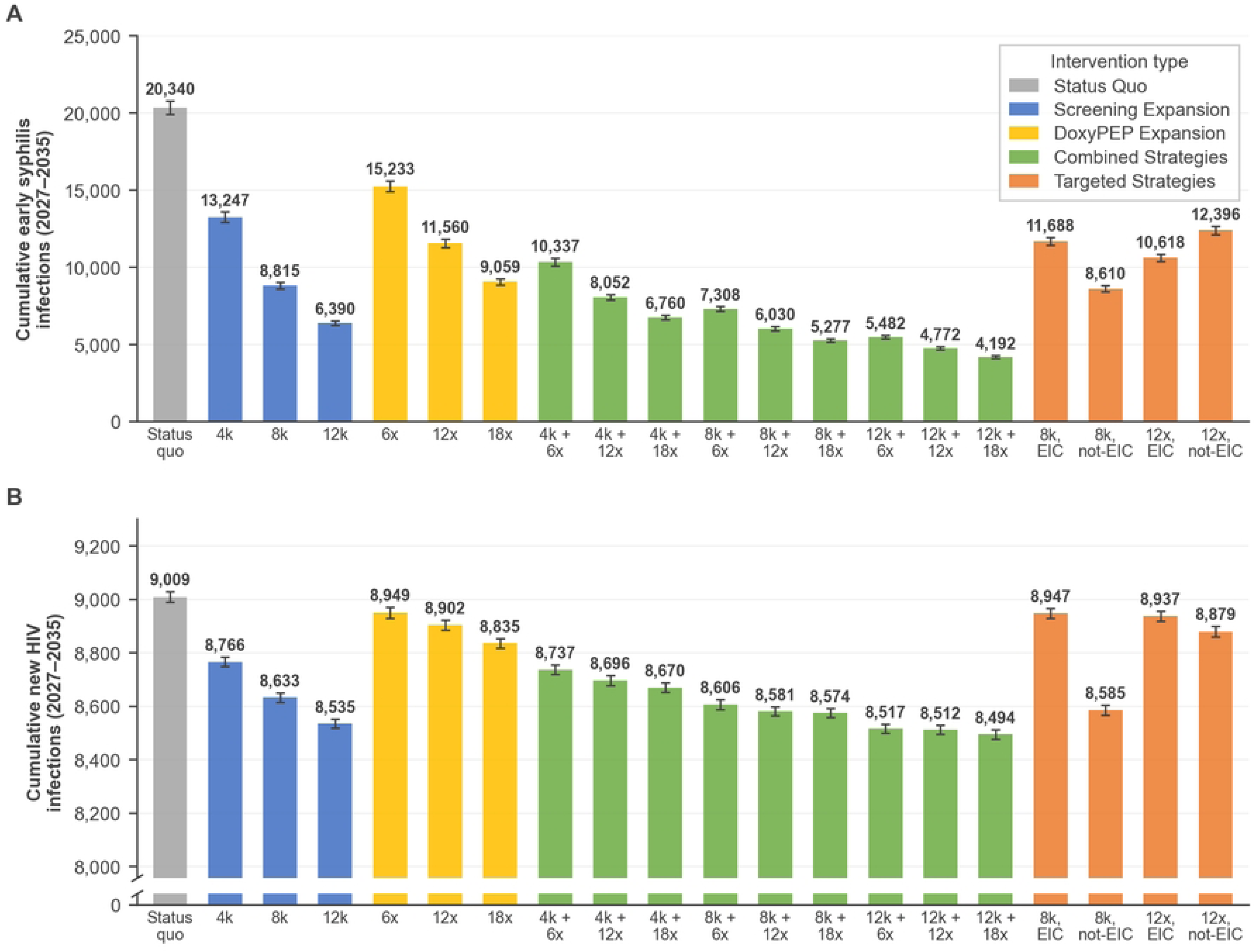
Projected early syphilis and HIV infections under intervention scenarios. **(A)** Cumulative new early syphilis infections and **(B)** cumulative new HIV infections among MSM during 2027–2035 under the status quo and every strategy in Table 3. Bars show the mean model outcome across 300 simulation iterations, given above each bar, and error bars show 95% bootstrapped uncertainty intervals; the grey bar is the status quo. Bar labels shorten the strategy names (for example, 4k + 6x is 4k Screening + 6x DP). The vertical axis of (B) is broken between 0 and 8,000. Yearly infections are shown in Appendix Fig S18. See Table 3 for intervention definitions. **Abbreviations:** DoxyPEP, doxycycline post-exposure prophylaxis; DP, DoxyPEP expansion; EIC, engaged in care; HIV, human immunodeficiency virus; MSM, men who have sex with men; not-EIC, not engaged in care.

All modeled interventions reduced cumulative incidence of both infections relative to the status quo, with larger relative reductions in syphilis than in HIV. Outreach screening of 4,000, 8,000, and 12,000 MSM per month averted 7,093, 11,526, and 13,951 early syphilis cases (35%, 57%, and 69%), respectively, compared with 5,107, 8,781, and 11,282 cases (25%, 43%, and 55%) under 6x, 12x, and 18x DoxyPEP expansion (Fig 2A). Screening expansion also averted more HIV infections, with 243–474 infections averted (2.7%–5.3%) across the three screening levels, compared with 60–173 (0.7%–1.9%) under DoxyPEP expansion (Fig 2B).

Combined strategies produced greater epidemiologic benefits than either intervention alone, with cumulative early syphilis incidence declining as screening and DoxyPEP expansion increased and cumulative HIV incidence declining mainly as screening increased. The most intensive combination, screening 12,000 additional MSM per month with 18x DoxyPEP expansion, reduced cumulative early syphilis cases to 4,192, averting 16,149 cases (95% UI: 15,766–16,532; 79.4%) and 514 (95% UI: 496–532; 5.7%) HIV infections (Fig 2). However, the combined benefits were smaller than the sum of those achieved by the corresponding individual interventions.

The impact of targeting differed by intervention and infection. Screening 8,000 MSM per month exclusively among not-EIC individuals averted more early syphilis cases than targeting EIC individuals (11,731 versus 8,652) or screening without targeting (11,526). The same pattern was observed for HIV, with approximately 424 HIV infections averted by targeting not-EIC individuals, compared with 62 by targeting EIC individuals and 376 without targeting. In contrast, targeting additional DoxyPEP initiation visits to EIC individuals averted more early syphilis cases than targeting not-EIC individuals (9,722 versus 7,944) or untargeted 12x DoxyPEP expansion (8,781), reflecting longer DoxyPEP use among EIC individuals. However, targeting not-EIC individuals averted more HIV infections than targeting EIC individuals (approximately 130 versus 72) (Fig 2).

Results for broader intervention ranges, outreach screening of 1,000, 2,000, and 16,000 MSM a month and 2x to 20x DoxyPEP expansion, and targeted interventions for all combinations, are shown in Appendix Figs S22 and S23 and Table S7. The cost per early syphilis case averted increased with intervention intensity, from $12,434 under 1k Screening to $21,195 under 16k Screening and from $6,041 under 4x DP to $10,875 under 20x DP. Across all targeted strategies, EIC targeting incurred lower costs and lower costs per early syphilis case averted than not-EIC targeting, whereas not-EIC targeting generally averted more HIV infections (Appendix Fig S23; Table S7).

### Economic Impact and Trade-offs

All intervention strategies increased total costs relative to the status quo (Fig 3). Among single-strategy interventions, outreach screening of 4,000, 8,000, and 12,000 MSM per month incurred incremental costs of $107.1 million, $189.6 million, and $260.6 million, respectively, compared with $37.1 million, $76.9 million, and $116.0 million under 6x, 12x, and 18x DoxyPEP expansion. DoxyPEP expansion had lower costs per early syphilis case averted ($7,264–$10,286 versus $15,097–$18,678 for screening expansion), whereas screening expansion had lower costs per HIV infection averted ($440,955–$550,093 versus $621,722–$723,168 for DoxyPEP expansion). However, the cost per HIV infection averted did not clearly differ between 8k or 12k Screening and 6x DP. For both intervention types, the cost per early syphilis case averted increased with intensity. The cost per HIV infection averted also increased with screening intensity but did not clearly differ across DoxyPEP expansion levels (Fig 3C; Appendix Table S7).

**Fig 3.**
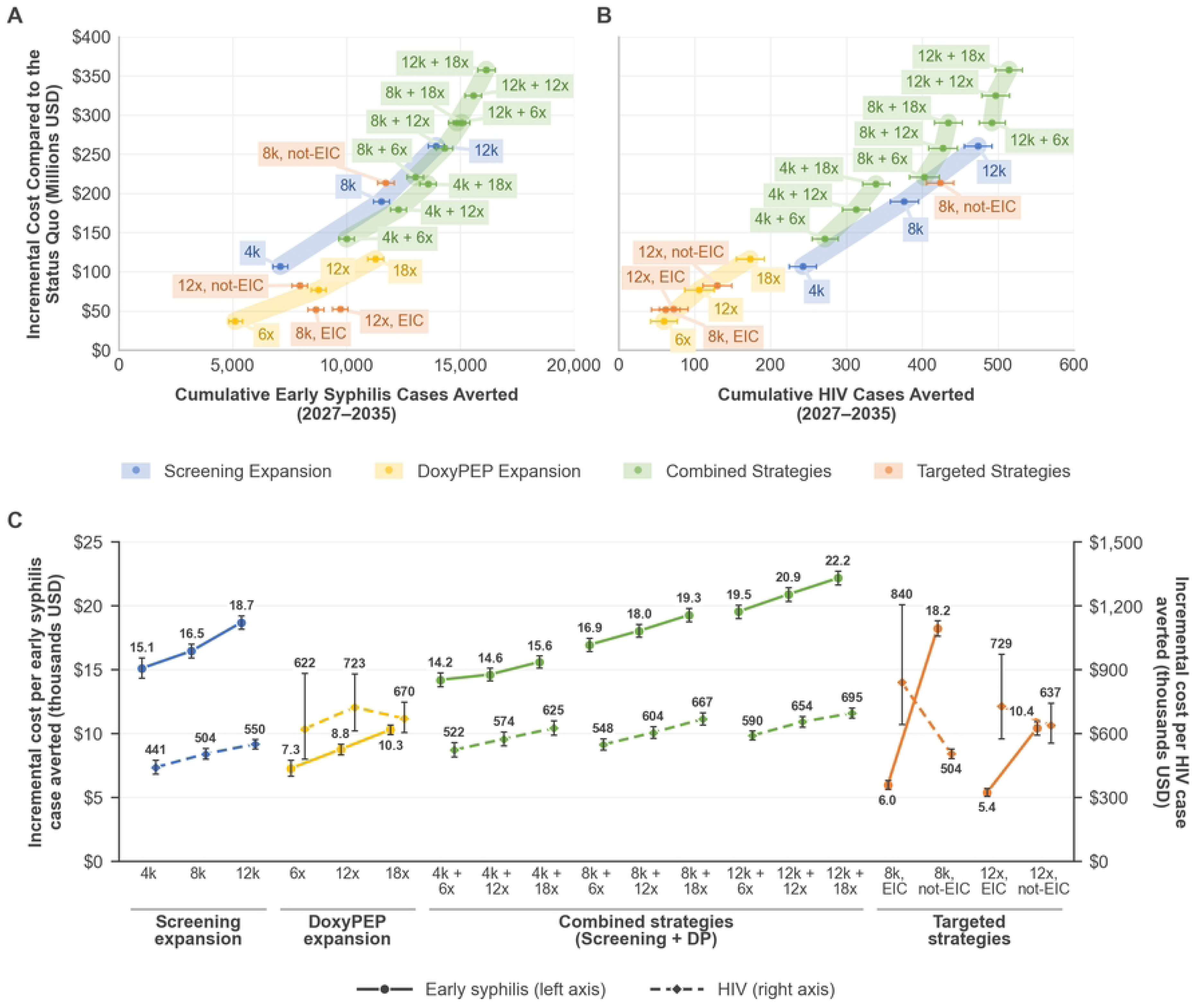
Incremental costs versus early syphilis cases and HIV infections averted, and incremental cost per infection averted. Cumulative incremental costs relative to the status quo during 2027–2035 are shown against (A) early syphilis cases averted and (B) HIV infections averted, for each intervention scenario. Each point is the mean of 300 simulation iterations, and the horizontal and vertical bars are 95% uncertainty intervals from 2,000 bootstrap resamples of the iterations, which reflect Monte Carlo variation only. Colors and shading group scenarios by intervention class: screening expansion (blue), DoxyPEP expansion (yellow), combined strategies (green), and targeted strategies by care-engagement status (orange). (C) Incremental cost per early syphilis case averted (solid lines and circles; left axis) and per HIV infection averted (dashed lines and diamonds; right axis) for each intervention scenario: the cumulative incremental cost during 2027–2035 divided by each outcome, so both ratios use the full incremental cost. Points are ratios of the means across the 300 iterations, with each value written beside its point, and error bars are 95% uncertainty intervals from the same bootstrap resamples; lines join the levels of one program or the EIC and not-EIC versions of a targeted strategy. Costs are in millions of 2024 US dollars in (A) and (B) and in thousands of 2024 US dollars in (C). **Abbreviations:** DoxyPEP, doxycycline post-exposure prophylaxis; DP, DoxyPEP expansion; EIC, engaged in care; HIV, human immunodeficiency virus; not-EIC, not engaged in care; USD, US dollars.

Combined strategies achieved greater epidemiologic benefits at higher costs. Incremental costs ranged from $142.0 million (4k Screening + 6x DP) to $357.8 million (12k Screening + 18x DP), with costs per early syphilis case averted of $14,194–$22,156 and per HIV infection averted of $522,326–$695,435. At a fixed screening level, adding DoxyPEP expansion provided additional benefits, but smaller than those achieved by DoxyPEP expansion alone. For example, adding 12x DP to 4k Screening averted an additional 5,195 early syphilis cases and 70 HIV infections at an additional cost of $72.4 million, compared with 8,781 early syphilis cases and 106 HIV infections averted by 12x DP alone.

Combinations with similar costs also revealed trade-offs between syphilis prevention, HIV prevention, and DoxyPEP use. For example, 12k Screening + 6x DP and 8k Screening + 18x DP incurred nearly identical incremental costs ($290.3 million versus $290.2 million). The former averted slightly fewer early syphilis cases (14,858 versus 15,064) but more HIV infections (492 versus 435), with 62% fewer person-years on DoxyPEP (97,504 versus 258,709). The differences in infections averted exceeded Monte Carlo uncertainty (95% UI of the difference: 114–295 early syphilis cases and 40–74 HIV infections).

Targeting interventions by care engagement status revealed different economic trade-offs (Fig 3). At a fixed screening volume of 8,000 MSM per month, targeting not-EIC rather than EIC individuals averted more early syphilis cases (11,731 versus 8,652) and HIV infections (424 versus 62), but incurred higher incremental costs ($213.8 million versus $51.7 million). In contrast, DoxyPEP expansion targeting EIC individuals averted more early syphilis cases (9,722 versus 7,944) but fewer HIV infections (72 versus 130) than targeting not-EIC individuals, at a lower incremental cost ($52.5 million versus $82.7 million). For both interventions, targeting EIC individuals resulted in lower costs per early syphilis case averted ($5,396–$5,975 versus $10,406–$18,222), whereas targeting not-EIC individuals resulted in lower costs per HIV infection averted ($504,393–$637,441 versus $728,503–$840,296), although the two 12x DP strategies did not clearly differ on this measure (Fig 3C; Appendix Table S7).

When targeted screening programs were compared under equal program budgets rather than equal screening volumes, targeting EIC individuals averted more early syphilis cases than targeting not-EIC individuals (7,611 versus 7,037), as lower screening costs allowed more individuals to be screened (6,374 versus 3,646 per month). However, targeting not-EIC individuals averted more HIV infections (258 versus 49) and incurred higher total incremental costs ($114.0 million versus $39.8 million), primarily due to additional HIV treatment costs not included in the matched program budget (Appendix Section 8.2, Fig S24).

### Costs by Category

Under the status quo, ART and PrEP accounted for most healthcare expenditures (Appendix Fig S19). The main drivers of incremental costs differed across intervention strategies (Fig 4). Screening expansion costs were primarily driven by outreach screening and HIV treatment, whereas DoxyPEP expansion costs were driven mainly by ongoing DoxyPEP care and HIV treatment. Additional HIV treatment accounted for 43%–55% of the incremental costs of untargeted screening expansion, 23%–26% of DoxyPEP expansion, and 33%–45% of combined strategies. Routine screening costs decreased under all strategies, reflecting the replacement of some routine screenings by outreach screening or the inclusion of DoxyPEP users’ screening costs in DoxyPEP follow-up care. Avoided syphilis treatment and symptom-driven visits offset 3.5%–14.6% of incremental costs.

**Fig 4.**
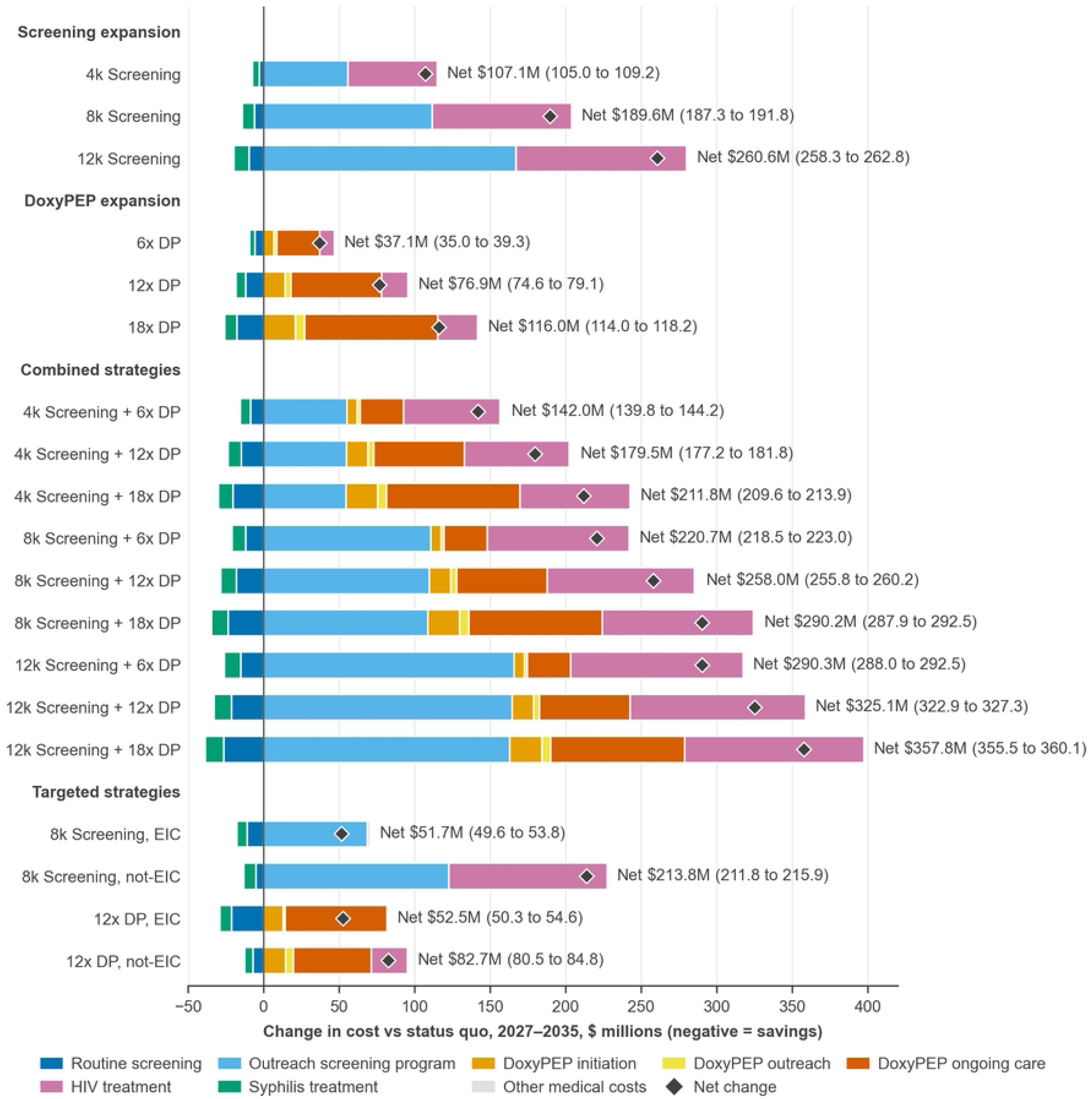
Cumulative incremental costs by intervention scenario and component, 2027–2035. Each bar splits the cumulative incremental cost of one intervention scenario relative to the status quo during 2027–2035 into its components; segments to the left of zero are cost offsets and segments to the right are added costs. Diamonds and whiskers show the net incremental cost and its 95% bootstrap uncertainty interval (UI), which are also given beside each bar. Components are routine screening, the outreach screening program, DoxyPEP initiation, DoxyPEP outreach, DoxyPEP ongoing care, HIV treatment, syphilis treatment (early and late latent syphilis), and other medical costs (symptom-driven syphilis visits, PrEP, and HIV confirmatory tests). The change in other medical costs ranged from −$0.9 million to $1.0 million across intervention scenarios, too small to see at this scale. Outreach costs apply to each person screened by an outreach screening program and to DoxyPEP initiations above the status quo (Table 2), and the HIV test at each screen is included in the screening components. Values are means across simulation iterations at the base-case transmission intensity, in millions of 2024 US dollars. ***Abbreviations:*** *ART, antiretroviral therapy; DoxyPEP, doxycycline post-exposure prophylaxis; DP, DoxyPEP expansion; EIC, engaged in care; HIV, human immunodeficiency virus; not-EIC, not engaged in care; PrEP, pre-exposure prophylaxis; UI, uncertainty interval*.

HIV treatment costs also explained much of the cost difference between targeted strategies. Among targeted DoxyPEP expansion strategies, HIV treatment accounted for $24.0 million of the $30.2 million higher incremental cost of targeting not-EIC rather than EIC individuals, primarily due to earlier HIV diagnosis and ART initiation following DoxyPEP initiation. Similarly, 8k Screening restricted to EIC individuals incurred only $1.3 million in additional HIV treatment costs (2% of its incremental cost), compared with 49% of the incremental cost under both untargeted 8k Screening and 8k Screening restricted to not-EIC individuals. These differences reflect the greater detection of undiagnosed HIV among not-EIC individuals.

Annual incremental costs remained positive throughout 2027–2035 and generally increased relative to status quo costs over time, reflecting accumulated ART costs following earlier HIV diagnosis and increasing DoxyPEP use (Appendix Fig S21; Appendix Table S8 for the other transmission intensities). In the first year, incremental costs ranged from $7.4 million to $21.2 million across screening expansion levels and from $1.9 million to $5.9 million across DoxyPEP expansion levels, primarily reflecting outreach screening costs and DoxyPEP initiation and ongoing care costs, respectively (Appendix Fig S20).

### Sensitivity Analyses

#### Transmission

Under the status quo, cumulative early syphilis cases from 2027 through 2035 ranged from 8,616 at the lowest transmission intensity (0.088) to 29,514 at the highest (0.100), compared with 20,340 in the base case (0.097). Across these scenarios, incremental costs varied by less than $18 million (at most 19% of the base-case value) for each intervention, whereas the number of cases averted increased with transmission intensity, resulting in substantially lower costs per early syphilis case averted. For instance, the cost per case averted decreased from $46,336 at 0.088 to $9,433 at 0.100 under 4k Screening, and from $25,364 to $4,153 under 6x DP (Appendix Figs S25–S28).

Despite these differences, the main comparative findings were largely preserved. At every transmission intensity, DoxyPEP expansion had a lower cost per early syphilis case averted than untargeted screening expansion, and 12x DP targeted to EIC individuals and 8k Screening targeted to EIC individuals consistently had among the lowest costs per case averted. The most intensive combined strategy (12k Screening + 18x DP) averted the most early syphilis cases at every intensity, ranging from 5,798 (67.3%) at 0.088 to 24,494 (83.0%) at 0.100. The relative rankings of strategies generally remained similar, with limited exceptions (Appendix Section 9.1).

#### DoxyPEP and syphilis treatment effectiveness

Reducing DoxyPEP protection to 80% and 50% of its base-case value decreased the early syphilis cases averted under DoxyPEP expansion to 84%–88% and 62%–73% of base-case benefits, respectively, with little change in incremental costs. Consequently, costs per early syphilis case averted increased by 13%–18% and 37%–62%, respectively (Appendix Section 9.2, Table S9). When the 50% reduction in DoxyPEP protection was combined with a 10% reduction in syphilis treatment recovery probability in the expansion strategies only, benefits declined further. Under 6x DP, only 33 early syphilis cases were averted (95% UI: −324 to 439), with no clear difference from the status quo. Under 12x and 18x DP, 3,534 (16.9%) and 6,158 (29.4%) cases were averted, respectively, at $23,444 and $19,670 per case averted. Unlike the other analyses, 18x DP had a lower cost per case averted than 12x DP, as reduced treatment recovery offset a smaller proportion of its prevention benefits. HIV infections averted also generally declined under reduced DoxyPEP and treatment effectiveness (Appendix Fig S29).

#### Costs

Alternative PrEP prices changed the incremental cost of each strategy by less than 1%, despite substantial changes in total status quo costs ($4,599–$9,748 million versus $6,999 million in the base case), because PrEP use differed little between intervention and status quo scenarios. In contrast, higher ART and outreach costs increased costs per infection averted, particularly for screening expansion. Under 4k Screening, the cost per early syphilis case averted increased from $15,097 in the base case to $31,965 with the highest ART cost and $38,542 with outreach costs increased tenfold, compared with increases from $7,264 to $11,075 and $10,570, respectively, under 6x DP. EIC-targeted strategies were less sensitive to ART costs because they did not reach individuals with undiagnosed HIV. Across all alternative unit costs, DoxyPEP expansion maintained lower costs per early syphilis case averted than untargeted screening, and the same six strategies as in the base case (6x DP; 12x DP; 18x DP; 12x DP, EIC; 12x DP, not-EIC; and 8k Screening, EIC) remained the lowest on this measure. Among these, 12x DP targeted to EIC individuals had the lowest cost per case averted under all assumptions except halved outreach costs, under which 8k Screening targeted to EIC individuals was marginally lower ($5,226 versus $5,321), with no clear difference between them. However, the relative economic advantage of screening for HIV prevention was less robust: under tenfold outreach costs, 4k Screening incurred $1.13 million per HIV infection averted, compared with $0.90 million under 6x DP, removing its base-case advantage, although the two estimates did not clearly differ, and with the bictegravir regimen cost, the two were nearly equal ($0.93 million versus $0.95 million) (Appendix Section 9.3, Table S10, Fig S30).

## Discussion

In this microsimulation of MSM in LAC, expanding screening and DoxyPEP substantially reduced projected early syphilis incidence and averted HIV infections from 2027 through 2035, although all strategies increased healthcare costs. DoxyPEP expansion had a lower cost per early syphilis case averted than untargeted screening, whereas screening generally had a lower cost per HIV infection averted. Combined strategies achieved greater epidemiologic benefits but at higher costs, with diminishing additional benefits as intervention intensity increased. These findings highlight the importance of evaluating both infections and their economic consequences when comparing syphilis prevention strategies.

The different economic performance of screening and DoxyPEP reflects their distinct mechanisms and interactions with HIV care. Outreach screening identifies and treats existing infections, while DoxyPEP prevents acquisition among individuals who use it. Because outreach screening, like routine screening, includes HIV testing, expanded screening can identify previously undiagnosed HIV and facilitate earlier ART initiation, contributing to greater reductions in HIV incidence. However, earlier HIV treatment also increases healthcare expenditures within the study period and accounts for a substantial share of screening expansion costs. These additional costs reflect improved access to HIV care rather than intervention delivery alone. Evaluating syphilis prevention without accounting for HIV would therefore overlook both important benefits and costs of integrated screening.

Our findings also demonstrate the importance of care engagement in intervention targeting. At equal screening volumes, targeting not-EIC individuals averted more syphilis and HIV infections than targeting EIC individuals, who already received more frequent routine screening. In contrast, targeting DoxyPEP expansion to EIC individuals achieved greater syphilis reductions at lower cost, mainly because they remained on DoxyPEP longer and added little HIV treatment cost. However, targeting not-EIC individuals produced greater HIV prevention benefits through earlier diagnosis and treatment. Notably, when targeted screening was compared under equal program budgets rather than equal screening volumes, EIC targeting averted more syphilis cases because lower delivery costs allowed more individuals to be screened. Thus, the preferred target population depends on the intervention, prevention objective, and resource constraints. Although building on existing care engagement may improve economic efficiency, prioritizing these populations alone risks leaving individuals with limited healthcare access underserved.

Combining screening and DoxyPEP further reduced infections, but their overlapping preventive effects produced diminishing incremental benefits. Different combinations also offered distinct trade-offs at similar costs. For example, 12k Screening + 6x DP averted more HIV infections and required 62% fewer DoxyPEP person-years than 8k Screening + 18x DP at a similar cost, with slightly fewer early syphilis cases averted. These findings suggest that maximizing intervention intensity is not necessarily the most efficient approach, and that selecting an intervention mix requires considering multiple health outcomes, implementation costs, and DoxyPEP exposure.

Previous modeling studies have projected modest to substantial reductions in syphilis incidence through DoxyPEP expansion, including when combined with increased syphilis screening [40–42]. These findings are consistent with our projections, although previous evaluations have largely focused on bacterial STIs rather than jointly quantifying HIV and syphilis outcomes. One study among Australian MSM found DoxyPEP strategies to be cost saving [43], unlike our findings. This difference may partly reflect differences in the infections and costs considered: that study included gonorrhea and chlamydia infections averted and assumed DoxyPEP was prescribed during existing clinic visits, whereas our analysis included DoxyPEP initiation, ongoing care, and additional HIV treatment costs following earlier diagnosis, but not gonorrhea or chlamydia outcomes. Consequently, some benefits of both screening and DoxyPEP were not captured, highlighting the importance of considering the full range of services and health outcomes when interpreting economic evaluations.

Sensitivity analyses showed that the magnitude of intervention benefits and their costs per case averted depended substantially on the underlying syphilis transmission intensity. However, because transmission intensity changed the early syphilis cases averted by every strategy in similar proportions while incremental costs changed much less, no strategy moved more than one place in the ranking by early syphilis cases averted or by cost per early syphilis case averted. Economic outcomes were also sensitive to HIV treatment and outreach costs, particularly for screening expansion, while alternative PrEP prices had little effect on incremental costs. DoxyPEP expansion consistently had lower costs per early syphilis case averted than untargeted screening across the examined transmission intensities and unit costs, although screening’s relative economic advantage for HIV prevention was less robust to high outreach and HIV treatment costs. Reduced DoxyPEP protection also weakened its benefits, particularly when combined with lower syphilis treatment recovery. Under the combined reductions, the estimated syphilis prevention benefit of 6x DoxyPEP expansion nearly disappeared. These exploratory scenarios illustrate how declining preventive or treatment effectiveness could alter the benefits of DoxyPEP expansion, but do not predict the emergence or consequences of AMR. Given ongoing concerns about AMR, long-term evaluation of DoxyPEP should consider both its preventive benefits and potential effects on antimicrobial effectiveness.

Several limitations should be considered when interpreting these findings. The model was calibrated to LAC surveillance data and reflects local epidemic patterns, healthcare engagement, and intervention coverage; applying the results to other settings would require local recalibration. Calibration included the COVID-19 pandemic years, during which temporary disruptions to healthcare access and screening may have affected observed diagnoses. As with other microsimulation models, simplifications were necessary to represent transmission, care engagement, diagnosis, and treatment. In particular, EIC status grouped individuals with different patterns of healthcare use, routine screening frequencies were based on recommended practices that may exceed actual utilization, and outreach screening randomly selected eligible individuals rather than representing specific recruitment approaches. Implementation at the modeled scale may also face workforce, outreach, and treatment access constraints. Treatment completion probabilities were held constant across scenarios, although expanded outreach may reach individuals facing greater barriers to treatment, potentially overestimating intervention benefits. These assumptions may affect the estimated benefits and relative performance of targeted strategies. Although sensitivity analyses examined several influential assumptions, the reported uncertainty intervals reflect Monte Carlo uncertainty rather than the full uncertainty in model parameters and structure.

The economic evaluation also has limitations. Costs and outcomes were assessed over 2027–2035 without discounting, excluding the full lifetime consequences of HIV infections prevented and earlier HIV diagnosis and treatment. The analysis excluded patient time, productivity losses, quality-of-life effects, and gonorrhea and chlamydia infections that may be detected or prevented through these interventions. These omissions may underestimate prevention benefits, although excluding patient time may also underestimate intervention costs. Because gonorrhea and chlamydia were not modeled, we could not evaluate DoxyPEP targeting based on recent bacterial STI history; targeting based solely on recent syphilis diagnosis was also not evaluated. The model combined primary, secondary, and early latent syphilis into one early stage and did not explicitly represent tertiary syphilis or neurologic, ocular, and otic complications, potentially underestimating the long-term health and economic benefits of syphilis prevention [44]. Similarly, HIV disease was represented by three Centers for Disease Control and Prevention stages defined by CD4 count, which determined disease progression and mortality but not transmission or costs; finer CD4 strata could affect projected HIV outcomes and expenditures. The model also did not explicitly represent AMR emergence and transmission, infectious case importation, or all biological interactions between HIV and syphilis, which could affect projected intervention benefits. In addition, costs were based on constant marginal unit costs without accounting for capacity constraints or economies of scale, potentially affecting the estimated costs of larger interventions. Finally, because health outcomes were not combined into a common measure, costs per infection averted support comparisons between strategies but do not establish whether they meet a cost-effectiveness threshold.

Future research should incorporate real-world implementation constraints, evolving DoxyPEP effectiveness and AMR, and additional STI outcomes to provide a more comprehensive assessment of prevention strategies. Better local data on screening practices, care engagement, outreach costs, and intervention continuation would improve projections and support adaptation to other jurisdictions. The framework could also be extended to optimize the allocation of screening and DoxyPEP under budget and capacity constraints while jointly considering HIV and syphilis outcomes. Overall, our findings suggest that integrated HIV and syphilis prevention planning should account not only for infections averted and program costs, but also for differences in healthcare engagement, downstream treatment needs, and the populations reached by each strategy.

## Data Availability

The simulation output data underlying all figures and tables, and the model inputs except those derived from surveillance data, are available on GitHub (https://github.com/citina/syphilis-hiv-lac-plosmed) and archived in Zenodo (https://doi.org/10.5281/zenodo.21737596). The code used in the analysis is available from GitHub (https://github.com/citina/syphilis-hiv-lac-plosmed) and archived in Zenodo (https://doi.org/10.5281/zenodo.21737596). The HIV and syphilis surveillance data used to calibrate the model are held by the Los Angeles County Department of Public Health (LAC DPH) and cannot be shared publicly because of confidentiality and legal restrictions they can be requested from the LAC DPH Division of HIV and STD Programs (http://publichealth.lacounty.gov/dhsp/), subject to a data use agreement and applicable approvals.

## Acknowledgments

We thank Joseph Osmundson for providing DoxyPEP-related data and for his helpful review and suggestions. We also thank Miguel I. Paredes for his thoughtful feedback and manuscript review.

## Supporting information

**S1 Appendix. Technical appendix.** Model structure and population; transmission and disease progression; screening, diagnosis, and treatment; costs; calibration and validation methods; intervention scenarios and sensitivity analyses; calibration and validation results; additional model results; and sensitivity analysis results (Sections 1–9, Tables S1–S10, and Figs S1–S30). **S1 CHEERS Checklist. CHEERS 2022 checklist.** Consolidated Health Economic Evaluation Reporting Standards 2022 checklist, with the location of each item in the manuscript and S1 Appendix.

